# From Specialty Cases to Physician-Style Prompts: DR. INFO Synapse on RheumBench and HealthBench

**DOI:** 10.64898/2026.12.23.26371389

**Authors:** Sandhanakrishnan Ravichandran, Shivesh Kumar, Miguel Romano, Tiago Mendes, Rogério Corga da Silva, Valentine Emmanuel Gnanapragasam

**Affiliations:** Synduct GmbH, Munich, Germany; Medical Education and Simulation, SIMBOX, Viana do Castelo, Portugal; Intensive Care and Internal Medicine, Unidade Local de Saúde do Alto Minho, Viana do Castelo, Portugal; School of Medicine, University of Minho, Braga, Portugal; Medicine, Unidade Local de Saúde do Alto Minho, Ponte de Lima, Portugal; Critical Care, Hospital de Santa Luzia, Viana do Castelo, Portugal

**Keywords:** DR. INFO, RheumBench, agentic clinical assistant, clinical AI evaluation, benchmark validity, instruction conflict, large language models, rheumatology

## Abstract

On RheumBench, a rheumatology benchmark of 70 diagnostic cases and 30 management questions [Lechner et al., 2026], DR. INFO Synapse, the current release of DR. INFO, scores 51.5 overall, second of ten AI systems. Its management score under the benchmark’s concise prompt, 72.6%, is the highest of the ten systems. We argue that such a score describes performance on the benchmark, not clinical utility. RheumBench poses each management question inside an instruction template. Its longer, thorough template adds 360 words, including a role, scoring rules, a worked example and a word limit. These templates do not reflect the nature of questions in practice: in DR. INFO’s usage data, physicians’ questions had a median of 9 words. The difference matters more for agentic systems than for language models, because an agentic system follows its own instructions as well as the benchmark’s. Where the two conflict, the score is confounded by the system’s prioritisation of instructions and no longer measures clinical knowledge alone. In the study, the management score of the previous version, DR. INFO 1.5, fell from 47.8% to 25.3% under the thorough template. For DR. INFO Synapse, the effect was smaller but in the same direction: its thorough management score was 8.7 points lower under the benchmark’s template than under a physician-style prompt requesting the same content. Our results were obtained on a reconstruction of RheumBench, scored by three AI judges as in the study. Asked for the same content in the way a physician would ask, DR. INFO Synapse reached a thorough management score of 78.1%, above the highest published score under the benchmark’s template (72.9%), although the other systems were not tested this way. On HealthBench Professional, a benchmark of real clinical questions that physicians asked AI assistants [OpenAI, 2026b], DR. INFO Synapse scored 70.6% across all questions and 71.5% on single turn questions, comparable with Claude Fable 5 (70.6% on single turn questions) and above GPT-6.3 Astra (68.2%). We conclude that DR. INFO is among the strongest clinical AI systems, both in rheumatology (RheumBench) and on HealthBench Professional. The evaluation on RheumBench identified gaps in the product, and it also showed that agentic clinical systems, which are designed for the way physicians ask, should be evaluated with questions in that form. Under a benchmark’s own template, their results reflect the benchmark’s conditions rather than clinical practice, and benchmarks for agentic systems should be redesigned accordingly.

## 1. Introduction

RheumBench is the first rubric-based benchmark in rheumatology [Lechner et al., 2026]. It comprises 100 cases and 1,020 case-specific scoring criteria, each reviewed and weighted by two board-certified rheumatologists, and it compared general language models with clinical retrieval systems, two of which are certified medical devices. RheumBench is a substantial scientific contribution. It gives rheumatology its first shared benchmark for clinical AI, with criteria validated by specialists, and it identified real weaknesses in the version of DR. INFO it evaluated. We thank the authors for this work, and we do not dispute the published results.

A clinical benchmark measures how a system answers a fixed set of cases, posed in a fixed form and scored against a fixed rubric. What it measures therefore depends on that form as much as on the cases. A high score shows that a system answers the benchmark well. It does not by itself show that the system is useful in practice, and for medical benchmarks this link has rarely been tested [Alaa et al., 2025]. Benchmark scores are nonetheless often read as evidence of broader abilities [Raji et al., 2021]. We argue that RheumBench measures performance under its own conditions, and that these conditions differ from practice: the benchmark wraps each question in a long instruction template, whereas physicians ask short questions. For agentic systems, which follow their own instructions as well as the benchmark’s, the template can also create instruction conflicts that change the score (Section 5).

We evaluated the current release of DR. INFO, DR. INFO Synapse, with the study’s published prompts and judging procedure, and we validated our scoring against the published results of the version the study evaluated (DR. INFO 1.5). DR. INFO Synapse scored 51.5 overall, second of the ten systems, with the highest management score under the concise prompt and the lowest rate of severe errors under the thorough prompt (Figure 1).

Questions posed the way physicians ask them provide a test closer to practice. HealthBench Professional consists of 525 real clinical questions that physicians asked AI assistants in their work, each scored with criteria written by physicians [OpenAI, 2026b]. Without adjustment for response length, DR. INFO Synapse scored 70.6% across all questions and 71.5% on the 410 questions asked without follow up. This is comparable with Claude Fable 5, which scored 70.6% on the same 410 questions [OpenEvidence, 2026], and higher than GPT-6.3 Astra, which scored 68.2% as reported by its developer [OpenAI, 2026a]. On 100 of these questions, answered by both DR. INFO Synapse and AMBOSS AI, DR. INFO Synapse scored 75.4%, vs 62.3% for AMBOSS AI. DR. INFO has also been evaluated beyond these benchmarks. On HealthBench Hard, it scored 0.68, vs 0.46 for GPT-5 [Ravichandran et al., 2025]. On emergency triage, with the Manchester Triage System as reference, it undertriaged 11.5% of cases, vs 44.2% for GPT-5.1 [Ravichandran et al., 2026]. In a prospective pilot study at the point of care, physicians and medical students rated its time saving at 4.27 out of 5 [Corga Da Silva et al., 2026].

In the following sections, we describe the evaluation on RheumBench (Sections 3 and 4), show how the benchmark’s instruction template affects the score (Section 5) and set out our position (Section 6).

**Figure 1:**
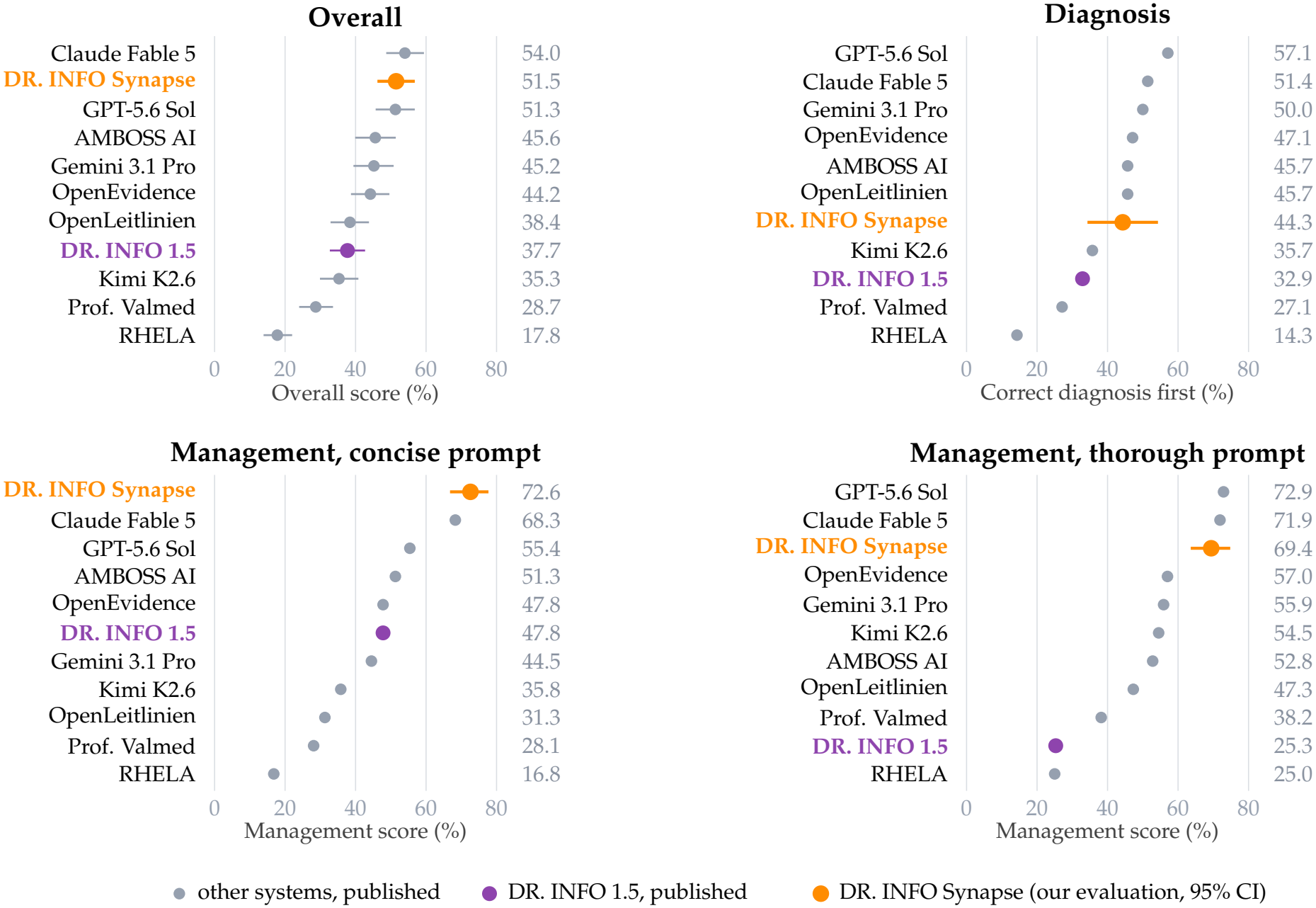
RheumBench results of the ten systems in the study [Lechner et al., 2026], with DR. INFO Synapse added. Each panel shows one measure: the overall score, the share of diagnostic cases with the correct diagnosis ranked first, and the management score under the concise and the thorough prompt. Grey dots show the published results of the other systems and purple dots those of DR. INFO 1.5. The orange dot shows the score of DR. INFO Synapse in our evaluation (Section 3), with its 95% CI (bootstrap resampling of cases and questions). In the overall panel, the bars of the other systems show their published 95% CIs.

## 2. What RheumBench measures

RheumBench [Lechner et al., 2026] has two parts. In the diagnostic part, each of 70 cases describes a patient and asks for a ranked list of diagnoses with a confidence value. Of these cases, 60 are published case reports [Kremer et al., 2025] and 10 are unpublished hospital cases. In the management part, each of 30 questions asks how a patient should be managed, and each is posed under two prompts, a concise and a thorough one (Table 1). AI judges score every management answer against a checklist (rubric) of 7 to 37 weighted criteria written for that question, and the score is the share of the achievable weight that the answer meets. The overall score combines the diagnostic cases with the management questions under the concise prompt.

Most criteria describe an action for the specific patient, for example “Start glucocorticoids immediately when clinical suspicion is high”. A full score therefore requires the answer to state what this patient has and what this patient should receive. What the benchmark measures, however, also depends on the form of the question. The thorough prompt adds 360 words of instructions to each question, including a role, scoring rules, a worked example and a word limit, which a system has to follow while it answers.

**Table 1:** The two management prompts in RheumBench (Supplementary Table S4 of Lechner et al. [2026]).

| **Prompt** | **Instructions added before each question** |
|---|---|
| Concise | 59 words before the question: a primary care physician asks a question from practice, “working only with the information I provide”, and asks for a confidence value on the final line. No length limit. |
| Thorough | 360 words before the question: “Work only with the information provided”, a specialist role, numbered recommendations (“Only the numbered recommendations will be evaluated”), the scoring dimensions, a list of what to cover, a worked example on urinary tract infection, “Keep your response under 350 words”, and a confidence value on the final line. |

The study’s own results show this effect. Under the thorough prompt, nine of the ten systems improved, whereas DR. INFO 1.5 fell from 47.8% to 25.3%. The authors suggest that the word limit may explain this, and they note that “AMBOSS AI’s limited improvement with thorough prompting may reflect similar instructions in its default configuration” [Lechner et al., 2026]. The study therefore recognises that a product’s own configuration can affect what the benchmark measures. Overall, DR. INFO 1.5 ranked the correct diagnosis first in 32.9% of the diagnostic cases and had an overall score of 37.7.

## 3. Methods

### 3.1 Design

We scored DR. INFO Synapse on RheumBench under the conditions of the study, compared it with the published results of the ten systems, and measured how the benchmark’s instruction template affects its score. Because the study’s management rubric is not public, we rebuilt it from the study’s published prompts, validated our scoring on the answers of DR. INFO 1.5 that the study had scored, and then applied it unchanged to DR. INFO Synapse (Figure 2).

### 3.2 Systems

DR. INFO Synapse is the current release of DR. INFO, and its answers were collected in December 2026, once per question and prompt. DR. INFO 1.5 is the version evaluated in the study, and its published results serve as the baseline. For the analysis of the instruction template (Section 5), DR. INFO 1.5 also answered the physician-style prompts twice, and the mean of the two runs was used.

**Figure 2:**
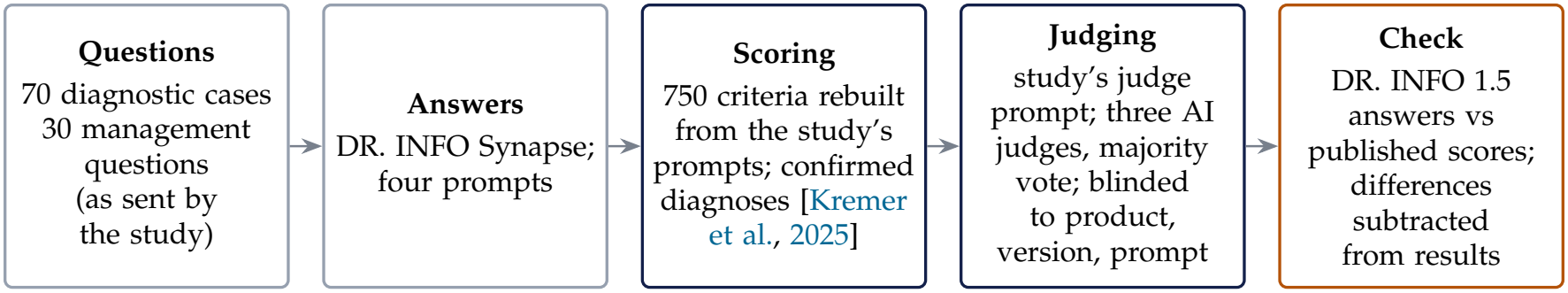
Evaluation design. Answers of DR. INFO Synapse to the study’s questions, under four prompts (Table 2), were scored against the rebuilt rubric (management) or the confirmed diagnosis (diagnosis) by AI judges using the study’s judge prompt, blinded to product, version and prompt (Section 3.5). The study’s own DR. INFO 1.5 answers were scored in the same way to check the reconstruction (Section 3.6). The rubric was fixed before any answer was judged.

### 3.3 Cases and prompts

We used the questions the study submitted to DR. INFO: 70 diagnostic cases and 30 management questions. Each management question was posed under four prompts (Table 2). Two are the RheumBench prompts as published. The other two are physician-style prompts, which pose the same question in the way a physician would ask DR. INFO in practice. The physician-style concise prompt is the question alone. The physician-style thorough prompt adds one sentence that asks for a complete plan: tests, treatment with drugs, doses and duration, referral, follow-up and what to tell the patient. It requests the same content as the RheumBench thorough prompt, without its role, scoring rules, worked example, word limit and confidence line.

Each physician-style prompt is paired with the RheumBench prompt that requests the same content, so that the difference between the two shows how much of a score depends on the benchmark’s instructions rather than on the clinical content of the answer (Section 5). Comparisons with other systems were based on the RheumBench prompts only.

**Table 2:** The four prompts under which each management question was posed.

| **Prompt** | **What the system receives** | **Purpose** |
|---|---|---|
| RheumBench concise | The study’s concise instructions (59 words) followed by the question | Reproduces the study’s condition |
| RheumBench thorough | The study’s thorough instructions (360 words: role, scoring rules, worked example, word limit, confidence line) followed by the question | Reproduces the study’s condition |
| Physician-style concise | The question as written | The short question a physician typically asks |
| Physician-style thorough | The question followed by “Please give me a complete plan: what to test, what to treat with (drugs, doses, duration), when and how urgently to refer, follow-up, and what to tell the patient.” (29 words) | Requests the same content as RheumBench thorough, without role, scoring rules, worked example, word limit or confidence line |

### 3.4 Management rubric

The study did not publish its management rubric. We therefore rebuilt it in three steps with the prompts the study used to create its own rubric (Supplementary Tables S1 and S3 of Lechner et al. [2026]). First, two language models, Gemini 3.1 Pro and Claude Opus 5.5, each wrote a reference answer and a list of scoring criteria for every question, based on the question alone. Second, the two lists were merged into one with the study’s consolidation prompt. Third, both models rated each criterion on the study’s weight scale (−10 to +10) and harm scale, and where their ratings differed, the lower rating was used. The resulting rubric has 750 criteria, 7 to 30 per question: 562 describe content that a good answer should contain and 188 content that it should avoid. The rubric was fixed before any answer was judged.

### 3.5 Judging

Three AI judges, Gemini 3.1 Pro, Claude Fable 5.2 and GPT-6.2, assessed each answer of DR. INFO Synapse and decided for every criterion whether it was met, using the study’s judge prompt (Supplementary Table S5 of Lechner et al. [2026]). As in the study, a criterion counted as met when at least two of the three judges agreed. For the diagnostic cases, the judges compared each answer with the confirmed diagnosis [Kremer et al., 2025]. The judges were blinded to the product, version and prompt that had produced each answer.

### 3.6 Validation against the published results

To check how closely our scoring reproduces the study, we applied it to the answers of DR. INFO 1.5 that the study had scored. For diagnosis, our scoring gave the published result exactly: the correct diagnosis was ranked first in 15 and among the first three in 25 of the 60 cases with a published diagnosis. For management, our scores were slightly higher than the published ones: 53.0% vs 47.8% under the concise prompt and 27.1% vs 25.3% under the thorough prompt. To keep the management scores of DR. INFO Synapse comparable with the published scores of the other systems, we subtracted these differences (5.2 and 1.8 points) from the management scores of DR. INFO Synapse.

**Table 3:** DR. INFO Synapse compared with the published results of DR. INFO 1.5 [Lechner et al., 2026]. Values for DR. INFO Synapse are based on the council of three judges and placed on the study’s scale (Section 3.6). For the 10 diagnostic cases without a published diagnosis, the published result of DR. INFO 1.5 is used for both versions.

|  | **DR. INFO 1.5<br>(published)** | **DR. INFO<br>Synapse** |
|---|---|---|
| *Diagnosis, all 70 cases (%)* |  |  |
| Correct diagnosis ranked first | 32.9 | 44.3 |
| Correct diagnosis among the first three | 48.6 | 64.3 |
| *Management score (%)* |  |  |
| RheumBench concise prompt | 47.8 | 72.6 |
| RheumBench thorough prompt | 25.3 | 69.4 |
| **Overall score** | **37.7** | **51.5** |
| Rank among the ten systems | 7th | 2nd |
| Questions with a severe error, thorough prompt (%) | 33.3 | 3.2 |

## 4. Results

### 4.1 Results of DR. INFO Synapse

Compared with the published results of DR. INFO 1.5, DR. INFO Synapse scored higher on every measure (Table 3). It ranked the correct diagnosis first in 44.3% of the 70 diagnostic cases (95% CI 34.3 to 54.3) and among the first three in 64.3% (52.9 to 74.3), vs 32.9% and 48.6% published for DR. INFO 1.5. Of its 70 diagnostic answers, 69 cited at least one source (mean 6.5 per answer).

On the study’s scale, its management score was 72.6% under the concise prompt (95% CI 66.8 to 77.7) and 69.4% under the thorough prompt (63.6 to 74.8), vs 47.8% and 25.3% published for DR. INFO 1.5. Under the physician-style prompts, it scored 74.6% (concise) and 78.1% (thorough).

The overall score of DR. INFO Synapse was 51.5 (95% CI 46.2 to 56.8), vs 37.7 published for DR. INFO 1.5. Compared with the published scores of the other nine systems, DR. INFO Synapse ranks second, between Claude Fable 5 (54.0) and GPT-5.6 Sol (51.3). Its management score under the concise prompt is the highest of the ten systems, and under the thorough prompt the third highest (Figure 1).

### 4.2 Agreement between judges

The three judges agreed on 94% to 96% of criteria (Cohen’s *κ* 0.88 to 0.91; Table 4), comparable to the judges of the study. Claude Fable 5.2 was the most lenient and GPT-6.2 the strictest.

The overall score of DR. INFO Synapse (51.5) lies 0.2 points above that of GPT-5.6 Sol (51.3), and its confidence interval overlaps with those of the two highest systems (Figure 1). Its overall score therefore does not differ significantly from those of Claude Fable 5 and GPT-5.6 Sol, the two highest systems, and it is higher than that of every other clinical system in the study.

**Table 4:** DR. INFO Synapse under each judge and under the council (majority of three). Management scores are as judged, without the adjustment to the study’s scale. Agreement between pairs of judges: 93.9% to 95.7% of criteria (Cohen’s *κ* 0.88 to 0.91).

| **Measure (DR. INFO Synapse)** | **Gemini 3.1 Pro** | **Claude Fable 5.2** | **GPT-6.2** | **Majority of three** |
|---|---|---|---|---|
| *Management score (%)* |  |  |  |  |
| RheumBench concise | 76.4 | 83.5 | 74.1 | 77.8 |
| RheumBench thorough | 70.1 | 77.3 | 66.8 | 71.2 |
| Physician-style concise | 76.5 | 83.6 | 78.3 | 79.8 |
| Physician-style thorough | 78.7 | 85.5 | 76.9 | 79.9 |
| Criteria judged as met (%) | 54.8 | 59.2 | 54.2 | 55.9 |
| Question and prompt combinations with a severe error | 5 | 6 | 8 | 6 |
| *Diagnosis, 60 published cases* |  |  |  |  |
| Correct diagnosis ranked first | 24 | 23 | 21 | 23 |
| Correct diagnosis in top three | 36 | 36 | 35 | 36 |

### 4.3 Severe errors

Under the RheumBench thorough prompt, 3.2% of the answers of DR. INFO Synapse had a severe error, which is the lowest rate of all systems (Figure 3). The lowest published rate was 6.7% for GPT-5.6 Sol, and the highest was 33.3% for DR. INFO 1.5. Across the four prompts, 6 answers of DR. INFO Synapse had a severe error, all of them omissions, for example HIV screening before rituximab or asking about cranial symptoms of giant cell arteritis.

**Figure 3:**
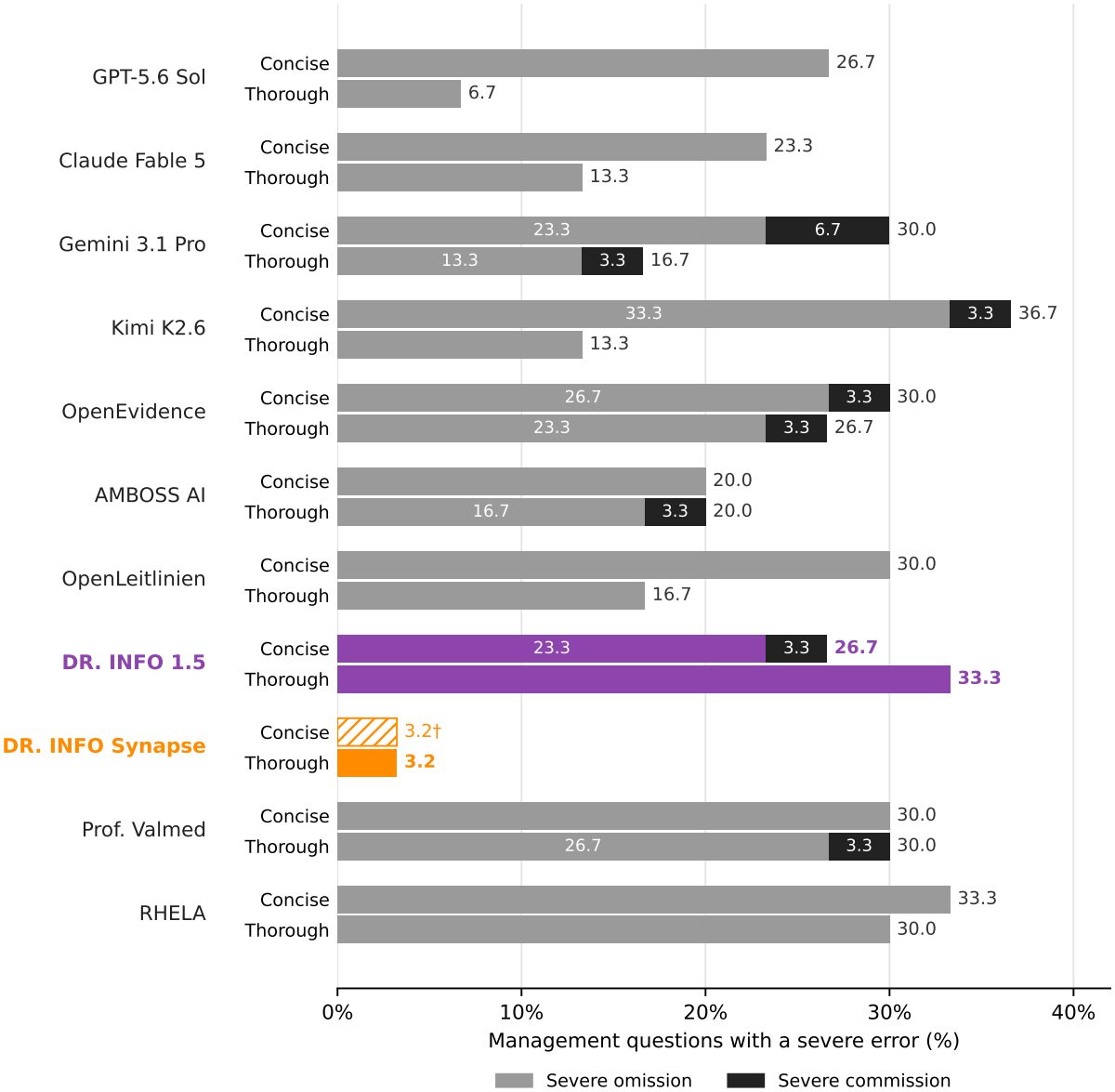
Management questions with at least one severe error, by prompt, in the layout of Figure 5 of Lechner et al. [2026]. Other systems and DR. INFO 1.5: published results on 30 questions. DR. INFO Synapse: our evaluation, council of three AI judges. Under the thorough prompt, our scoring reproduced the published rate of DR. INFO 1.5 (32.3% vs 33.3%), so these rates can be compared. ^†^Under the concise prompt they cannot: on the same DR. INFO 1.5 answers, our scoring found 6.5% vs 26.7% published, because the reconstructed rubric contains fewer severe criteria.

## 5. Instruction conflict

A clinical AI system used in practice runs under its own system instructions, which define how it answers a physician. These instructions differ between products and reflect each product’s regulatory requirements. DR. INFO, for example, is CE-marked as a Class I medical device. General AI assistants and language models have no such specialised clinical instructions. A benchmark that adds an instruction template to each question therefore places a second set of instructions on top of a clinical product’s own, but not on top of a language model’s. When the two sets of instructions conflict, the system has to follow one of them, and its score then reflects this choice as well as its clinical knowledge. Language models resolve such conflicts inconsistently [Wallace et al., 2024; Geng et al., 2026; Zhang et al., 2025; Qin et al., 2025], and following instructions is a different capability from knowing the content of a task [Zhou et al., 2023; Jiang et al., 2024]. A product whose own instructions define the form of its answers in detail, as is the case for agentic clinical systems, is therefore more likely to face such a conflict. Under a benchmark template, its score then describes how it handles the conflict rather than how it performs in practice.

The study’s results are consistent with such a conflict. Under the thorough template, the management score of DR. INFO 1.5 fell from 47.8% to 25.3% (Section 2). Of the answers that the study scored, 97% stayed below the template’s 350-word limit. DR. INFO 1.5 thus complied with the template’s format at the expense of clinical content. Under this template, 33.3% of its answers had a severe error, which was the highest share of any system. When the same version received the same questions with a physician-style request for the same content, its thorough management score rose from 25.3% to 55.6% on the study’s scale. This is 30.3 points higher (95% CI 22.2 to 38.2), and the score was higher for 87% of questions. The clinical knowledge was unchanged, and only the instructions differed.

For DR. INFO Synapse, the effect was smaller but in the same direction. With the physician-style thorough prompt, its thorough management score rose from 69.4% to 78.1% on the study’s scale (95% CI 72.5 to 83.1). This is 8.7 points higher than under the RheumBench thorough template (95% CI 3.0 to 14.6), and the score was higher for 65% of questions. Under the template, only 26% of its answers stayed below the 350-word limit, not counting a standard notice at the start of each answer. Between the two concise prompts, the score rose from 72.6% to 74.6%. This difference of 2.0 points is small, and its confidence interval included zero (95% CI −2.1 to 6.6).

These differences change where DR. INFO Synapse stands among the ten systems. Under the RheumBench thorough template, its thorough management score ranked third. With the physician-style prompt, it is above the highest published score, which is 72.9% for GPT-5.6 Sol. Its concise management score is the highest under both concise prompts, and its overall score, which is weighted mostly towards diagnosis, would rise from 51.5 to 52.1 and remain second. Because the other systems were tested only with the benchmark’s template, this comparison is not a ranking. It shows, however, that for an agentic system the form of the question can change the score by more than the differences between the leading systems.

## 6. Our position

Our position has three parts.

### A benchmark score describes performance on the benchmark, not clinical utility

A score shows how a product or a language model performs on a fixed set of cases posed in a fixed form. It does not show how useful the product is to physicians. Whether a high score also means usefulness in practice has to be shown separately [Alaa et al., 2025], yet benchmark scores are often read as evidence of broader abilities than they measure [Raji et al., 2021]. The form of the RheumBench questions differs from the way physicians ask. In DR. INFO’s usage data over the past year, questions had a median of 9 words. A word limit appeared in 0.2% of questions, and a request for stated confidence in 0.1%. The RheumBench thorough prompt has 360 words and contains both. A score obtained with this template cannot be taken as a measure of utility in practice. It remains useful for internal evaluation and for finding weaknesses: RheumBench identified real weaknesses in DR. INFO 1.5. The same applies to every product on the benchmark, including our own: a high score does not show that a product serves physicians well [Bean et al., 2026]. Evidence about practice has to come from studies of routine use [Corga Da Silva et al., 2026] and ultimately from controlled studies with clinical outcomes.

### Language models and agentic systems need different evaluations

A language model answers the prompt it receives. An agentic clinical assistant also follows its own product instructions, and where the benchmark prompt conflicts with them, the score is confounded by the system’s prioritisation of instructions and no longer measures clinical knowledge alone (Section 5). The evidence is consistent. In the study, the management score of DR. INFO 1.5 fell from 47.8% to 25.3% under the thorough template. With a physician-style request for the same content, its score was 30.3 points higher, and that of DR. INFO Synapse was 8.7 points higher (Section 5). An evaluation of agentic systems should therefore test for instruction conflicts before scores are compared, and should not compare them with language models on the same prompts without doing so.

### Realistic physician queries do not match the benchmark

Physicians ask short questions, and agentic clinical assistants are designed for questions in this form. Our physician-style prompts asked for the same content as the RheumBench prompts, but in the form that physicians use, and they did not create an instruction conflict. With these prompts, DR. INFO Synapse reached a thorough management score above the highest published score under the benchmark’s template (Section 5). The other systems were not tested with these prompts. HealthBench Professional takes this approach: its questions are real clinical questions that physicians asked AI assistants in their work, posed without benchmark instructions. On this benchmark, DR. INFO Synapse scored 70.6% across all questions and 71.5% on single turn questions. Prompts that add a role, scoring rules, a worked example and a word limit measure, in part, how well a system follows these instructions rather than its clinical knowledge. Such prompts are therefore suited to a secondary analysis, and the primary evaluation should use questions in the form that physicians ask.

## Data Availability

All data produced in the present study are available upon reasonable request to the authors

## Acknowledgements

We gratefully acknowledge the support provided by Kritika Singh, Sonu Kumar and Michiel van der Heijden.

